# Is HIV Stigma Gendered in Rwanda? The Role of Gender-Inequitable Norms in the 2025 Demographic and Health Survey

**DOI:** 10.64898/2026.12.05.26369744

**Authors:** Dongwook Kim

## Abstract

HIV stigma persists, yet evidence on gendered disparity in discriminatory attitudes toward people living with HIV (PLWH), and the mechanisms underlying them, remains limited. Using the 2025 Rwanda Demographic and Health Survey (DHS), a secondary analysis was conducted among women aged 15-49 and men aged 15-59. Two analytic samples were defined, and survey-weighted logistic regression was performed. To characterize the role of intimate partner violence (IPV)-justifying attitudes in the gender gap in discriminatory attitudes toward PLWH, a Karlson-Holm-Breen (KHB) decomposition was conducted. In the analytic sample (N = 20,703) of respondents who had heard of HIV, women were more likely than men to hold discriminatory attitudes toward PLWH (aOR 1.13, 95% CI 1.00-1.27), and approximately 38% of this gap was explained by IPV-justifying attitudes. Among 353 self-reported HIV-positive respondents, women reported higher enacted (aOR 2.34, 95% CI 1.26-4.32) and internalized (aOR 3.03, 95% CI 1.51-6.06) stigma than men. Women bear a double burden of gender-inequitable norms and HIV stigma. Gender responsive, locally grounded interventions and provider training are needed.

## Introduction

More than four decades have passed since acquired immune deficiency syndrome (AIDS) was described as a novel disease in 1981 and the causative relationship between human immunodeficiency virus (HIV) and the syndrome was established in 1985 (Kallings, 2008). However, stigma associated with HIV persists and acts as a pernicious stressor that leads to harmful affective, cognitive, behavioral and physiological responses among individuals, thereby undermining the ability of people living with HIV (PLWH) to experience hope and resilience (Earnshaw et al., 2022). HIV-related stigma is enacted through varied forms of discrimination in many corners of the globe, particularly in sub-Saharan African countries (Dada et al., 2024). Despite growing social acceptance driven by advocacy efforts and medical advances that prolong life and prevent acquisition, such as pre-exposure prophylaxis (PrEP), HIV stigma has not receded but continues to evolve. In everyday life, it manifests as gossip, mockery, and ridicule, while the absence of supportive discourse pushes PLWH toward careful information management (e.g., selective disclosure). This, along with blame for perceived irresponsibility due to sexual transmission, has led to a ‘stigma paradox’ even after the introduction of antiretroviral therapy (ART; (Bonnington et al., 2017).

Growing concern suggests that prevailing views that treat PLWH as hidden threats and burdens are detrimental to global efforts to normalize conversations about HIV/AIDS and modernize health communication (Hainsworth et al., 2020). In 2026, for instance, a senior Ghanaian medical educator publicly urged people not to be deceived by the healthier appearance of PLWH, framing those who look well as not to be trusted (Dei, 2026). Critics noted that such framing conflates the visible health that modern treatment makes possible with deception, thereby recasting a therapeutic success as a reason for suspicion (Dei, 2026). In parallel, the viral claim that most military applicants had tested positive for HIV – singling out HIV among many screened conditions – which national authorities and fact-checkers debunked as false (Bekoe, 2026; Nyarko, 2026). The fact that stigma can be reinforced through public messaging, even in an era when Undetectable = Untransmittable (U=U) has been established science since 2016, illustrates how slowly communication has caught up with the science (Prevention Access Campaign, 2016; Rodger et al., 2016).

Beyond individual bias, structural drivers, such as criminal HIV statutes (Boakye et al., 2024; Symington et al., 2022), the absence of or political resistance to anti-discrimination legislation (Hagopian et al., 2017), and chronic underfunding of community stigma-reduction efforts (Attal et al., 2021; Molesworth et al., 2025), entrench the status quo and enable regression toward earlier moralized stereotypes(Steward et al., 2023). A review that analyzed dozens of frameworks and measures of HIV-related stigma found that law and policy had received the least attention (Ferguson et al., 2022). Qiu and colleagues (Qiu et al., 2022) argue that place and social position shape HIV stigma, finding that stigma was greater in rural areas, calling for heightened attention to socio-structural conditions. Gender is a salient dimension of HIV-related stigma in the sub-Saharan African context. In their study to identify attitudes towards PLWH and its associated factors in 15 sub-Saharan African nations (Teshale & Tesema, 2022), women were slightly more likely than men to hold discriminatory attitudes toward PLWH, although the association was not statistically significant (AOR, 1.02; CI, 0.99-1.06). Women also showed a higher prevalence of discriminatory attitudes than men, and this gap widened at lower levels of HIV-related knowledge (Singh & Shri, 2023). Stigma is gendered not only in who holds it but in who bears it. Women living with HIV also face a disproportionate burden of enacted stigma spanning the household, healthcare, and institutional settings. Such abuses include forced sterilization (Hampanda & Rael, 2018), discriminatory treatment in antenatal and maternity care (Edeh et al., 2026), and disclosure-related intimate partner violence (IPV;(Apiribu et al., 2022; Colombini et al., 2016). These patterns are embedded in broader gender-inequitable norms. Where society normalizes unequal gender attitudes, such as the justification of IPV, stigmatizing responses to PLWH may be reinforced, disproportionately against women (Amin, 2015; Lin et al., 2024). Yet sex has hitherto entered these models as just one covariate among many, and where its effect appears, it is null or goes unreported, or is omitted altogether (Bharat et al., 2014; Diress et al., 2020; Kibralew et al., 2026; Melkam & Fente, 2024). Even where women and men were modeled separately (Singh & Shri, 2023), the gap was described rather than tested, explained through gender norms, or examined alongside the stigma that PLWH themselves experience. These questions have seldom been asked together, least of all in Rwanda.

To address this gap, this study uses the 2025 Rwanda Demographic and Health Survey (DHS) to examine five questions, among women and men who have heard of HIV and among self-reported people living with HIV:

RQ1. What is the prevalence of discriminatory attitudes toward PLWH, and does it differ by sex?

RQ2. Does any gender gap persist after adjustment for sociodemographic, HIV-related, and media factors?

RQ3. To what extent is the gap accounted for by attitudes justifying IPV, as a proxy for gender-inequitable norms?

RQ4. Among PLWH, does enacted stigma differ by sex?

RQ5. Among PLWH, does internalized stigma (shame) differ by sex?

To my best knowledge, this is the first study in Rwanda to examine stigma held and stigma experienced together, and to link the gender gap to gender-inequitable norms.

## Method

### Study design and Data

Secondary data analysis was conducted using the 2025 Rwanda DHS. DHS data are collected through nationally representative, cross-sectional surveys designed to gather comprehensive information on a wide range of demographic and health indicators (Croft et al., 2023). While the specific scope and design of the DHS program may vary across participating nations, surveys are generally conducted approximately every five years in over 90 countries worldwide. From the main DHS data archive, the following datasets were selected, requested, and extracted for this study: the Individual Recode (IR) file, which contains data on women interviewed aged 15 to 49, and the Men’s Recode (MR) file, for men interviewed aged 15 to 59. The IR and MR files were pooled into a single dataset, and standard DHS sample weights (v005/1,000,000 for women, mv005/1,000,000 for men) were applied (Croft et al., 2023). From this, two analytic subsamples were created. For discriminatory attitudes, of the 20,752 respondents who had ever heard of HIV or AIDS, 20,703 (14,199 women, 6,504 men) had complete data on all model variables and constituted the analytic sample. The second subsample, for enacted and internalized stigma, comprised respondents who self-reported as HIV-positive (270 women, 83 men).

### Variables

#### Outcome variables

The primary outcome of interest for RQ1 through 3 was *discriminatory attitudes toward people living with HIV*. This comprised two items: (m)v825(“Would buy vegetables from vendor with HIV”) and (m)v857a (“Children with HIV should be allowed to attend school with children without HIV”). A response of ‘No’ to either item was coded as 1 (discriminatory), ‘Yes’ to both items as 0 (non-discriminatory), and all other responses as missing (NA). Earlier DHS rounds included two additional items: willingness to care for a relative with HIV at home, and the wish to keep a relative’s HIV status secret (Gebregziabher et al., 2018). Neither was collected in the 2025 Rwanda DSH, so they could not be included. The secondary outcomes for RQ 4 and 5, internalized stigma and enacted stigma, were measured only among respondents who self-reported as HIV-positive. Internalized stigma (v866/mv866) was measured by the item: “Respondent feels ashamed of HIV status.” Responses were dichotomized as 1 for ‘agree’ and 0 for ‘disagree.’ Other responses were coded as missing. Enacted stigma captured a variety of experienced discrimination/mistreatment, including “people talk badly (v867a/mv867a),” “someone else disclosed status (v867b/mv867b),” and “verbally insulted/harassed/threatened (v867c/mv867c).” If the respondent chose “yes” to either one of those, were coded as 1 (enacted stigma).

#### Independent variables

The principal exposure was respondent sex, a binary variable (women vs. men, with men as the reference group). Covariates in the main models were drawn from sociodemographic, HIV-related, media, and gender-attitude domains. Sociodemographic covariates were marital status (v501/mv501), categorized as in union, formerly in union, or never in union; age (v012/mv012) was treated as a continuous variable (range 15-59; women were aged 15-49 and men 15-59); educational attainment (v106/mv106), categorized as no education, primary, secondary, or higher. Administratively, Rwanda comprises five provinces (the City of Kigali, the Northern, Southern, Eastern, and Western provinces) with the City of Kigali as the national capital and the country’s most urbanized area. Accordingly, region of residence was reconstructed into three categories as Kigali, other urban, and other rural, derived from v024 (region) and v025 (urban/rural).

HIV-related covariates were awareness of antiretroviral therapy (v837/mv837; “heard of ARVs to treat HIV”), coded as yes or no, and ever having been tested for HIV (v781/mv781), coded as yes or no. Media exposure was defined as accessing any of three media at least once a week: reading a newspaper (v157/mv157), watching television (v159/mv159), or listening to the radio (v158/mv158); respondents exposed to at least one on a weekly basis were coded as exposed. Internet use (v171a/mv171a) was defined as ever having used the internet (any response other than “never”).

As a proxy for gender-inequitable norms, attitudes justifying IPV were measured by the number of circumstances in which respondents considered wife-beating to be justified (v744a-v744e/mv744a-mv744e), resulting in a count ranging from 0 to 5.

Two variables were used only in sensitivity analyses. Household wealth was measured by the DHS wealth index (v190), a composite measure of cumulative living standards (e.g., ownership of selected assets, dwelling characteristics such as flooring material, toilet facilities, etc.) with five categories (quintiles). Comprehensive HIV knowledge (derived from v754cp, v754dp, v756, and v754jp) was excluded from the main models because of a large number of missing responses.

#### Statistical analysis

All analyses were carried out in R (version 4.6.1) using the *survey* package, accounting for the complex survey design through primary sampling units (v021), strata (v022), and individual sample weights (v005/1,000,000); strata with lonely PSUs were handled with a conservative variance adjustment. Survey-weighted logistic regression was fitted with a quasi-binomial family, and associations from multivariable models were summarized as adjusted odds ratios (AORs) with 95% confidence intervals (CIs). Design-based Wald tests were used for categorical predictors.

To begin with, sample characteristics were described using weighted percentages for categorical variables and weighted means for continuous variables, overall and by sex (RQ1). To examine whether women and men differed in discriminatory attitudes and whether any gap persisted after adjustment (RQ1–RQ2), survey-weighted logistic regression models were fitted in sequential blocks: sociodemographic covariates (Model 1); adding HIV-related covariates (Model 2); adding media and internet exposure (Model 3); and adding attitudes justifying IPV (Model 4). The sex odds ratio was tracked across models. Because applying sampling weights alone may not yield correct standard errors in complex surveys, all models incorporated the full survey design (weights, clustering, and stratification) (De Souza-Lima et al., 2026)

A Karlson-Holm-Breen (KHB) decomposition examined the pathway from sex (X) to discriminatory attitudes toward PLWH (Y) through attitudes justifying IPV (Z), a proxy for gender-inequitable norms (Breen et al., 2013; Karlson et al., 2012). KHB was used because rescaling precludes direct comparison of coefficients across nested models in logistic regression. The total and direct effects of sex were compared on a common scale, and the indirect (mediated) effect was computed. CIs were obtained from 500 survey bootstrap replicates using the percentile method. This reflects only statistical accounting, not causal mediation.

Among respondents who self-reported as HIV-positive, survey-weighted logistic regression compared enacted stigma (RQ4) and internalized stigma (RQ5) by sex, adjusting for marital status and age.

Robustness was assessed through sensitivity analyses. First, the sample was restricted to ages 15-49. “Don’t know” responses were recoded as non-discriminatory. Each discriminatory-attitude item was analyzed separately. A seven-item IPV-justification measure was substituted. The model was additionally adjusted for household wealth.

#### Ethical consideration

This study depended on the 2025 Rwanda Demographic and Health Survey, a publicly available and de-identified dataset. Therefore, no primary data was collected. The original survey protocol, including informed consent procedures, was approved by the ICF Institutional Review Board and the Rwanda National Ethics Committee. Access was granted by the DHS program upon registration. Because the analysis used de-identified, publicly available data, the University of South Alabama Institutional Review Board determined that it did not constitute human subjects research and did not require IRB review (IRBNet ID 2503592-1).

## Results

### Descriptive results

Based on the 2025 Rwanda DHS, discriminatory attitudes toward PLWH were modestly higher among women than men (12.8% vs. 10.2%). Women were also more than twice as likely as men to justify wife-beating in at least one of five situations (29.6% vs. 13.8%) and reported lower exposure to mass media and the Internet (Table 1). Given the large analytic sample, nearly all sex differences were statistically significant and should be interpreted carefully in light of their magnitude rather than significance alone.

**Table 1.**
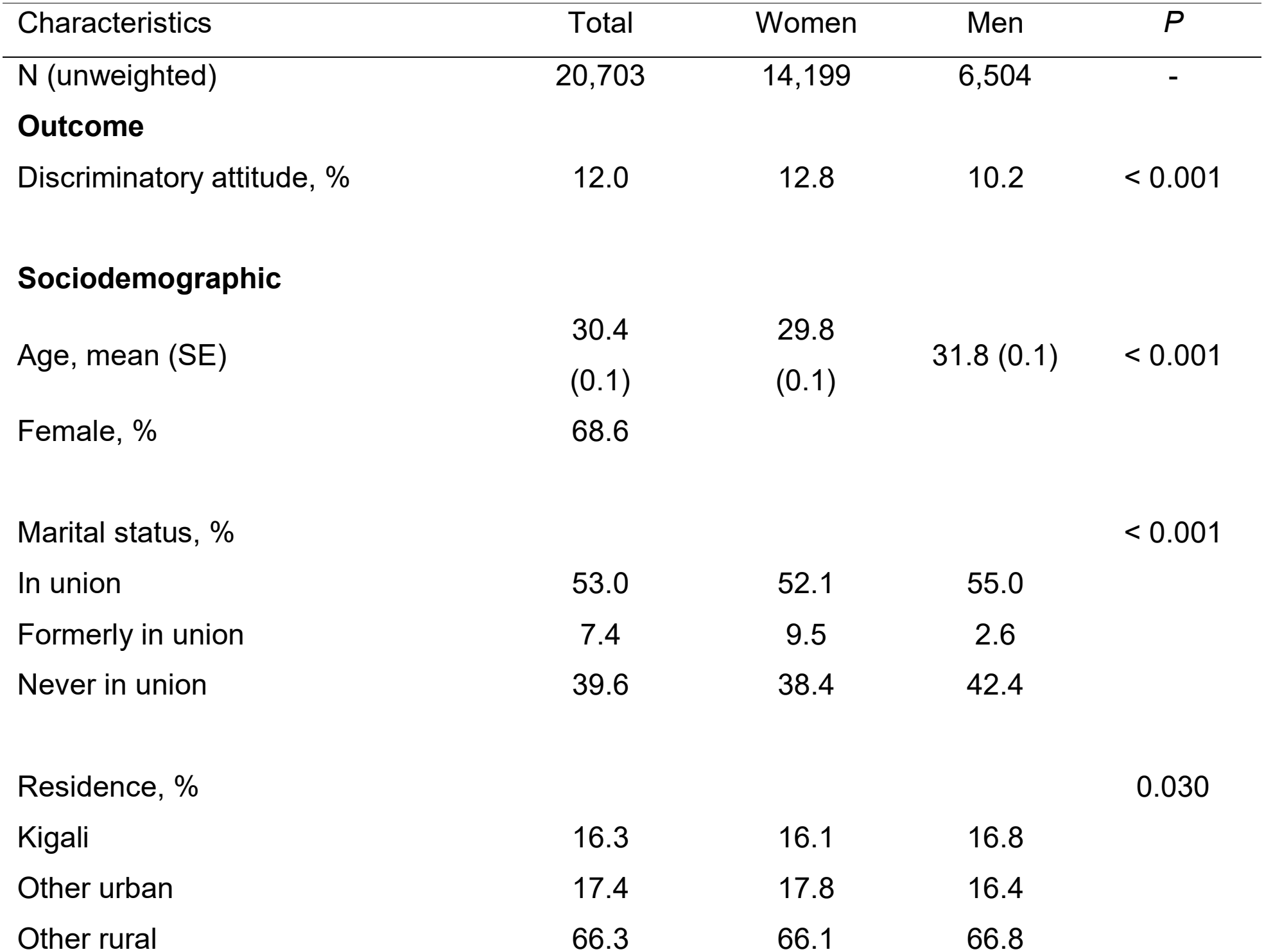
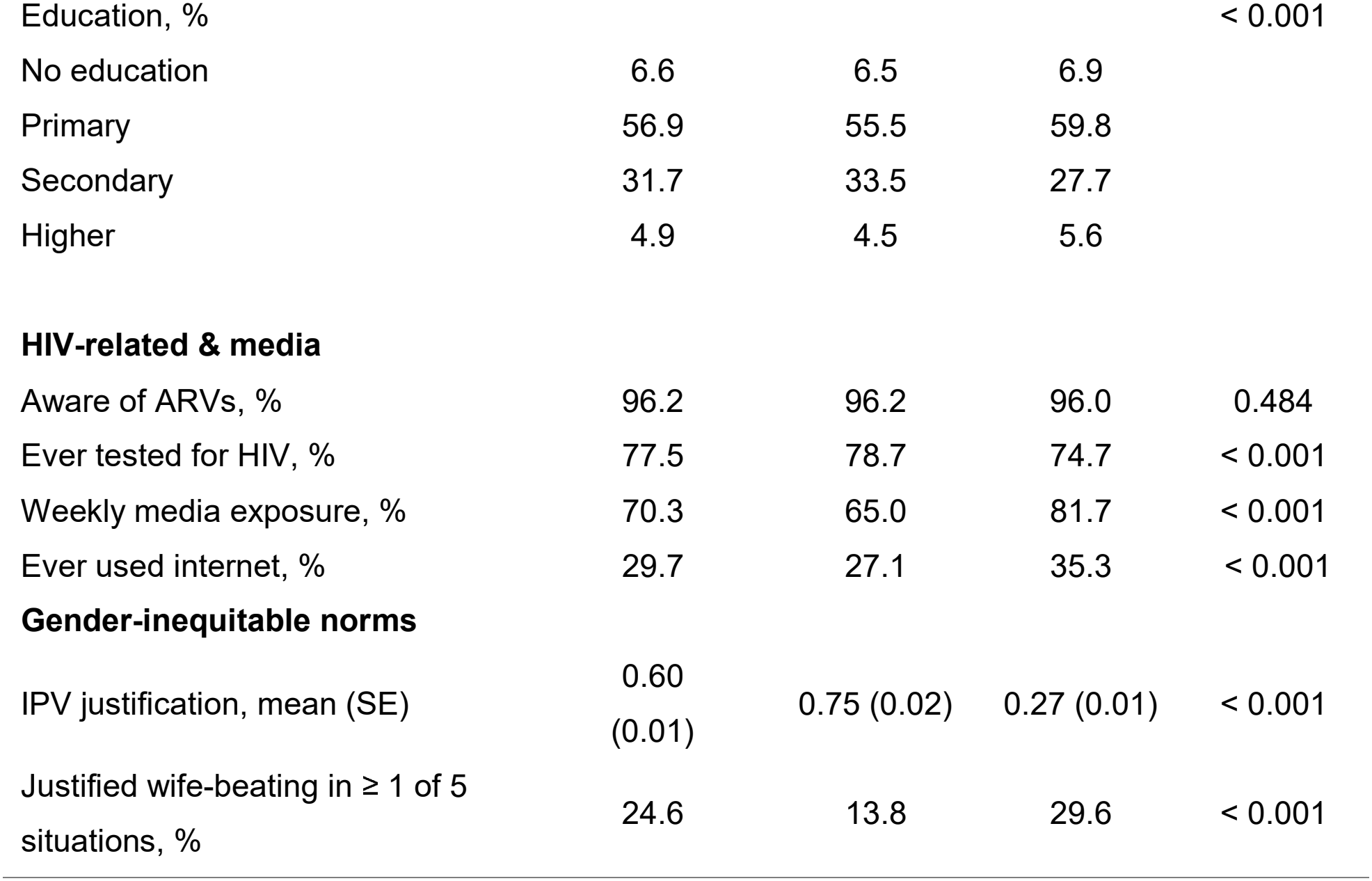
Weighted sample characteristics, overall and by sex (N=20,703)

| Characteristics | Total | Women | Men | *P* |
|---|---|---|---|---|
| N (unweighted) | 20,703 | 14,199 | 6,504 | - |
| **Outcome** |  |  |  |  |
| Discriminatory attitude, % | 12.0 | 12.8 | 10.2 | < 0.001 |
| **Sociodemographic** |  |  |  |  |
| Age, mean (SE) | 30.4 (0.1) | 29.8 (0.1) | 31.8 (0.1) | < 0.001 |
| Female, % | 68.6 |  |  |  |
| Marital status, % |  |  |  | < 0.001 |
| In union | 53.0 | 52.1 | 55.0 |  |
| Formerly in union | 7.4 | 9.5 | 2.6 |  |
| Never in union | 39.6 | 38.4 | 42.4 |  |
| Residence, % |  |  |  | 0.030 |
| Kigali | 16.3 | 16.1 | 16.8 |  |
| Other urban | 17.4 | 17.8 | 16.4 |  |
| Other rural | 66.3 | 66.1 | 66.8 |  |
| Education, % |  |  |  | < 0.001 |
| No education | 6.6 | 6.5 | 6.9 |  |
| Primary | 56.9 | 55.5 | 59.8 |  |
| Secondary | 31.7 | 33.5 | 27.7 |  |
| Higher | 4.9 | 4.5 | 5.6 |  |
| **HIV-related & media** |  |  |  |  |
| Aware of ARVs, % | 96.2 | 96.2 | 96.0 | 0.484 |
| Ever tested for HIV, % | 77.5 | 78.7 | 74.7 | < 0.001 |
| Weekly media exposure, % | 70.3 | 65.0 | 81.7 | < 0.001 |
| Ever used internet, % | 29.7 | 27.1 | 35.3 | < 0.001 |
| **Gender-inequitable norms** |  |  |  |  |
| IPV justification, mean (SE) | 0.60 (0.01) | 0.75 (0.02) | 0.27 (0.01) | < 0.001 |
| Justified wife-beating in ≥ 1 of 5 situations, % | 24.6 | 13.8 | 29.6 | < 0.001 |

### Gender differences in discriminatory attitudes toward PLWH

Table 2 presents survey-weighted logistic regression results for discriminatory attitudes toward PLWH by sex, estimated in nested blocks: Model 1 included sociodemographic covariates; Model 2 added HIV-related covariates (awareness of ARVs and HIV-testing experience); Model 3 added media and internet exposure; and Model 4 took into account attitudes justifying IPV. Women had higher adjusted odds of discriminatory attitudes toward PLWH in every model. The sex aOR attenuated from 1.31 (95% CI 1.17-1.46) in Model 1 to 1.13 (95% CI 1.00-1.27, *p* = .043) in Model 4, with the largest reductions occurring once media and internet exposure (Model 3) and attitudes justifying IPV (Model 4) were taken into account.

**Table 2.** Gender differences in discriminatory attitudes toward PLWH: stepwise survey-weighted logistic regression (aOR for women vs. men)

|  | Model 1 | Model 2 | Model 3 | Model 4 |
|---|---|---|---|---|
| Women (vs. men), AOR<br>[95% CI] | 1.31<sup>***</sup><br>[1.17-1.46] | 1.36<sup>***</sup><br>[1.22–1.52] | 1.24<sup>***</sup><br>[1.11–1.40] | 1.13<sup>*</sup><br>[1.00–1.27] |
| Sociodemographic | ● | ● | ● | ● |
| HIV-related<br>(ARV, testing) | ○ | ● | ● | ● |
| Media & internet | ○ | ○ | ● | ● |
| IPV justification (0-5) | ○ | ○ | ○ | ● |
| Designed-based AIC | 14,339 | 14,091 | 13,996 | 13,876 |
| ΔAIC | 463 | 216 | 120 | 0 |

In the fully adjusted model, each additional year of age was associated with lower odds of discriminatory attitudes (aOR = 0.97, 95% CI 0.96-0.98). Lower educational attainment was associated with more discriminatory attitudes; relative to higher education, no education (aOR = 4.16) and primary education (aOR = 2.63) showed higher odds, whereas secondary education did not differ significantly. Compared with residents of the capital (Kigali), those in other urban (aOR = 1.27) and other rural (aOR = 1.31) areas had higher odds. Awareness of ARVs (aOR = 0.38), HIV-testing experience (aOR = 0.60), media exposure (aOR = 0.73), and internet use (aOR = 0.69) were protective respectively. Each additional situation in which wife-beating was justified was positively associated with discriminatory attitudes towards individuals with HIV (aOR = 1.18, 95% CI 1.15-1.22). Model fit improved across the nested specifications, with the design-based AIC values (Lumley & Scott, 2015) decreasing from Model 1 (14,339) to Model 4 (13,876). The addition of IPT-justifying attitudes lowered the AIC by 120 (Model 3→4), indicating that gender-inequitable norms contributed to fit significantly.

**Figure 1.**
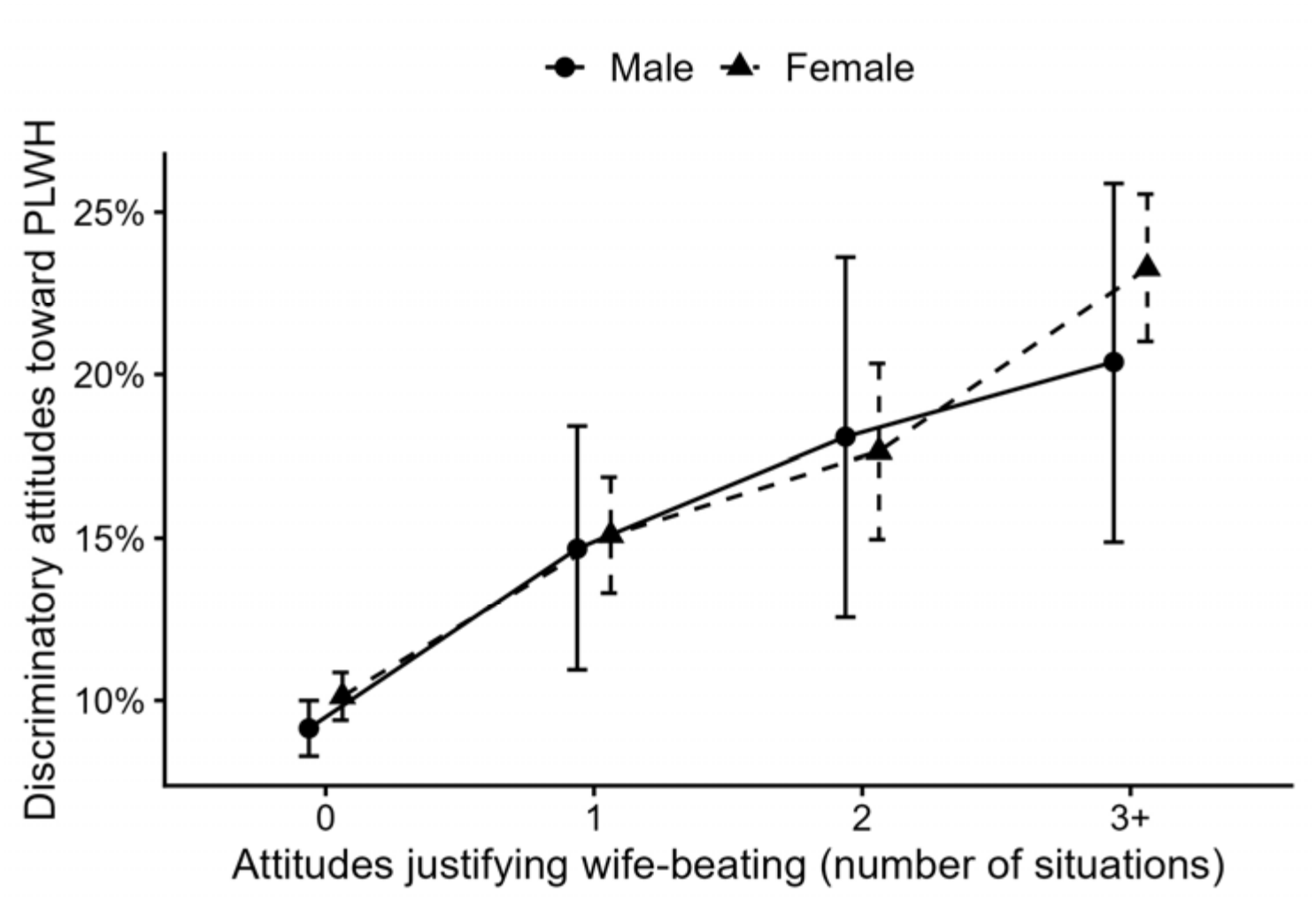
Weighted prevalence of discriminatory attitudes toward PLWH by sex across levels of attitudes justifying wife-beating

### Decomposition of the gender gap (KHB)

To identify pathways from sex to discriminatory attitudes toward PLWH, a KHB decomposition was conducted using Model 4 as the base model, with IPV-justifying attitudes factored as the mediator. The total effect of sex was 0.194 (z = 3.30, *p* < .001), which was decomposed into direct and indirect components. The direct effect, the effect of sex net of IPV-justifying attitudes, remained but was attenuated (β = 0.121, z = 2.03, *p* = .042). The indirect effect operating through IPV-justifying attitudes was 0.073 (z = 9.55, *p* < .001), indicating that IPV-justifying attitudes accounted for approximately 38% of the total effect of sex on discriminatory attitudes toward PLWH (see Table 3).

**Table 3.** Decomposition of the sex difference in discriminatory attitudes toward PLWH (KHB)

| Effect | Estimate | SE | z | *P* |
|---|---|---|---|---|
| Total effect | 0.194 | 0.059 | 3.30 | < .001 |
| Direct effect | 0.120 | 0.059 | 2.03 | .042 |
| Indirect effect | 0.073 | 0.008 | 9.55 | < .001 |

*Note*. Estimates are on the log-odds scale. Standard errors from 500 bootstrap replicates. Base model: Model 4 covariates; mediator: IPV-justifying attitudes. Total = Direct + Indirect; components may not sum exactly due to rounding.

### Enacted and internalized stigma among PLWH, by sex

Of the 353 self-reported PLWH (women, n=270; men, n=83), 60.4% of women versus 41.4% of men reported enacted stigma, and 45.6% of women versus 17.7% of men reported internalized stigma (feeling shamed of their HIV status; Table 4). After controlling for age and marital status, women living with HIV had a predicted odds of facing enacting stigma 2.34 times that of men (aOR = 2.34, 95% CI 1.26-4.32, *p* = .008). Likewise, women had a predicted odds of experiencing internalized stigma 3.03 times than of men, after controlling for the same covariates (aOR = 3.03, 95% CI 1.51-6.06, *p* = .002).

**Table 4.** Enacted and internalized stigma among self-reported PLWH, by sex.

| Outcome | Women %<br>(95% CI) | Men %<br>(95% CI) | Unadjusted OR<br>(95% CI) | Adjusted OR<br>(95% CI) |
|---|---|---|---|---|
| Enacted stigma | 60.4<br>(54.0-66.9) | 41.4<br>(29.3-53.5) | 2.16<br>(1.23-3.79)<sup>**</sup> | 2.34<br>(1.26-4.32)<sup>**</sup> |
| Internalized stigma | 45.6<br>(38.9-52.4) | 17.7<br>(8.8-26.6) | 3.90<br>(2.02-7.53)<sup>***</sup> | 3.03<br>(1.51-6.06)<sup>***</sup> |

<sup>\*\*</sup> *p* < .01, <sup>\*\*\*</sup> *p* < .001

### Sensitivity analyses

Five sensitivity analyses assessed the robustness of the sex difference (Figure 2). The forest plot (Figure 2) presents the adjusted odds ratios with 95% CI from the main model (Model 4) and five alternative specifications, with filled and open circles indicating significant and non-significant estimates. The association was consistent in direction and magnitude across all specifications (aOR 1.12-1.20). It remained significant when men were restricted to the women’s age (15-49) and when household wealth index (an asset-based composite grouped into five categories from poorest to richest) was added. Under the single-item outcomes and the 7-item IPV scale, the point estimates were similar although the confidence intervals crossed the null. In an additional analysis, excluding the 352 self-reported HIV-positive respondents from the discriminatory-attitudes sample did not significantly change the association (aOR = 1.14, 95% CI 1.01–1.28, *p* = .035).

**Figure 2.**
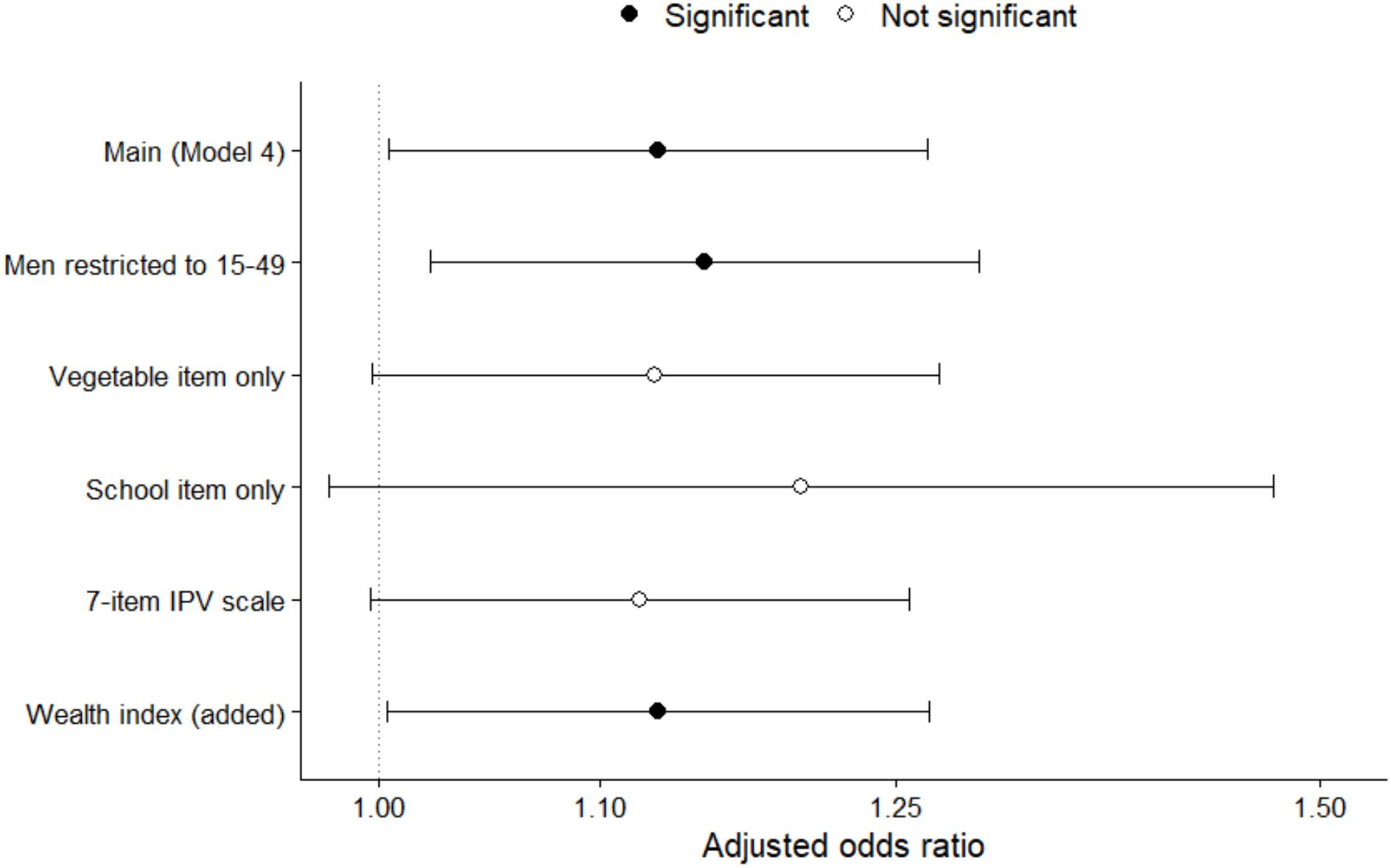
Sensitivity analyses of the adjusted odds of discriminatory attitudes toward PLWH across alternative specifications

## Discussion

The present study examined gender differences in discriminatory attitudes toward PLWH among people who had heard of HIV/AIDS in Rwanda. Regarding the first research question, women had higher adjusted odds of holding discriminatory attitudes than men. This contrasts with Teshale and Tesema (2022), who found little gender difference in such attitudes, but aligns with a cross-sectional study across 64 low- and middle-income countries in which men had lower odds than women, with comparable prevalence patterns (Mendez-Lopez et al., 2024). Nonetheless, the evidence is mixed, as another study reported men holding more prejudicial attitudes than women (Sullivan et al., 2020). Notably, Rwandan women have been reported to have the lowest prevalence of HIV-related stigma, a negative response to at least one of four stigma questions (45.4%) among six sub-Saharan African countries (Gebregziabher et al., 2018), so the within-country gender gap observed here emerges. Together, these findings suggest that de-stigmatizing efforts may not reach women as effectively, or that knowledge gains do not consistently translate into attitude change. However, the measure itself warrants careful interpretation. In sub-Saharan Africa, women spend more time and take responsibility in domestic care and child-rearing than men (Charmes et al., 2025; Mugehera & Parkes, 2020), and both discrimination items concern domains central to women’s daily lives (e.g., purchasing food, children’s schooling). Women may therefore respond more readily and protectively to these specific scenarios, so their reported discriminatory attitudes may be inflated relative to men’s rather than reflecting a true difference in underlying stigma.

Turning to the second research question, the study reveals correlates of discriminatory attitudes toward PLWH other than sex. In the fully adjusted model (M4), younger, lower education, and residence in rural or other urban areas (relative to Kigali) were associated with higher odds of holding discriminatory attitudes toward PLWH. These patterns were observed in prior reports (Mendez-Lopez et al., 2024; Yonko et al., 2024). For the rural association, however, the evidence is not consistent (Yonko et al., 2024). Consistent with prior research (Diress et al., 2020; Kibralew et al., 2026; Melkam & Fente, 2024), awareness of ARVs, prior HIV-testing experience, media exposure, and internet use were associated with lower odds of the outcome. Endorsing more IPV-justifying situations was also associated with higher discriminatory attitudes. A recent study explains that a lack of awareness regarding human rights and gender equality increases the likelihood of holding false beliefs about HIV/AIDS as well as justifying domestic violence (Baranczuk et al., 2019). Wealth showed no independent association, possibly because its socioeconomic signal was already engrained in education and media exposure.

The third research question disentangled how much of the gender gap in discriminatory attitudes operates through IPV-justifying attitudes. The decomposition showed that the gender gap operated substantially through IPV-justifying attitudes: the indirect path was robust (OR 1.08, *p* < .001), while the direct effect of sex attenuated to borderline significance once these attitudes were taken into account (OR = 1.13, *p* = .042). About 38% of the gender difference was attributable to this pathway. This reinforces that stigma is not a personal trait but is socially constructed, reinforced, and perpetuated (Kim, 2026). In a foundational study, Herek and Capitanio (1998) found that behavioral intentions to avoid persons with HIV/AIDS were predicted by beliefs about contagion, a pattern they termed “functional consensus.” It indicates that instrumental, contagion-based beliefs drive avoidance even among people who also hold symbolic attitudes. In the present context, the stigma captured by these items likewise appears largely instrumental. The symbolic dimension that does operate seems rooted less in homophobia than in gender-inequitable norms. Whereas homophobia ties HIV stigma to sexual minority status in some settings, that link appears weak here. Instead, IPV-justifying attitudes, a proxy for gender-inequitable norms and prevalent across the region (Lusey et al., 2018), may shape how harshly PLWH are judged (as blameworthy, unclean, or deserving of punishment), adding a moral dimension of its own.

Tolerance of such violence within a patriarchal system, which stands in tension with Rwanda’s broader efforts to advance gender equality (Guariso et al., 2018; Niyonzima & Bayu, 2023), may reinforce prejudice toward an already-vulnerable population and over time, erode social cohesion. Taken together, these findings suggest that tackling HIV stigma alone is unlikely to be sufficient, without also challenging the gender-inequitable norms that underpin broader social and structural challenges in Rwanda (see also Consolée & Starke, 2026).

Finally, the study examined the experiences of PLWH in Rwanda and assessed whether a gender gap was present. Among the self-reported HIV-positive subsample, after adjustment for marital status and age, women were more likely than men to experience HIV-related discrimination (aOR 2.34, 95% CI 1.26-4.32, *p* = .008). The pattern held for internalized stigma. Women had almost three times the odds of reporting shame about their HIV status compared with men (aOR 3.03, 95% CI 1.51-6.06, *p* = .002). These findings echo those of the prior work. In a South African study of how PLWH experience stigma, being female increased the likelihood of experiencing both medium and high overall HIV-related stigma compared to males (Peltzer & Pengpid, 2019). Similarly, women reported greater fear of HIV disclosure and discrimination than men in Ethiopia (Ataro et al., 2020). This may reflect societal expectations that hold women to higher moral standards and, when these are perceived to be violated, censure them as promiscuous, compounded by gender-inequitable norms (Ataro et al., 2020). Traditional expectations of female “virtue” and modesty may amplify experiences of discrimination, leading women living with HIV to resort to non-disclosure and self-isolation, which ultimately reinforces self-stigmatization (Lin et al., 2024).

Some limitations should be considered when interpreting the study results. First, the discriminatory-attitude measure may overstate women’s attitudes, because both items concern domains closely connected with women’s daily lives and could elicit skewed responses. Second, HIV status was self-reported rather than clinically confirmed, which may introduce misclassification. Third, the HIV-positive subsample was small, particularly among men (n = 83), which limits the precision of the stigma estimates. Finally, because the data are cross-sectional, the observed associations cannot be interpreted as causal.

Despite these limitations, the findings carry implications for policy and service innovation. HIV-related stigma has been associated with poorer quality of life among PLWH (Parcesepe et al., 2020), so the heavier stigma burden may carry tangible consequences for women’s wellbeing. Rwanda, and by extension other settings facing similar challenges, could pair interventions that reduce discriminatory attitudes in the general population with gender-sensitive counseling and peer-support programs for women living with HIV (Ataro et al., 2020), who may otherwise remain silent under the weight of stigma. Such efforts should be accompanied by political commitment to normalize conversations about HIV across care settings. Establishing dedicated, stand-alone, stigma-informed, specialized HIV care services may be ambitious in the short term, especially in resource-limited sub-Saharan African settings. However, training primary care providers to deliver such care, update their knowledge, decenter pathologizing approaches, and adopt person-first language need not wait.

## Conclusions

Using a national survey, this study provides empirical evidence of gender differences in discriminatory attitudes toward PLWH and in the experience of stigma among PLWH. After adjustment for sociodemographic and HIV-related covariates, women were more likely than men to hold prejudicial attitudes toward PLWH, and IPV-justifying attitudes, a proxy for gender-inequitable norms, accounted for a meaningful part of this gap. Women living with HIV also faced higher levels of enacted and internalized stigma. In conclusion, this points to a double burden borne by women, and suggests that reducing stigma will require strengthening education and provider training alongside efforts to challenge gender-inequitable norms. Although the findings center on women’s disproportionate burden, men living with HIV also reported substantial enacted (41.4%) and internalized (17.7%) stigma and should not be overlooked. Interventions should be gender-responsive rather than women-focused.

Future research would benefit both the research and practice communities. First, qualitative local studies could help explain why these gendered variations occur and identify their root causes. The associations among IPV-justifying attitudes, heteronormativity, and HIV stigma also remain poorly articulated in the literature. Because standardized surveys such as the DHS record only binary sex, gender-diverse and sexual minority populations were not represented. Future research using gender-inclusive measures could examine whether these groups face distinct forms of HIV stigma. Finally, future work should address evolving HIV stigma and care challenges in the current context.

## Author Contributions

D.K. is the sole author and was responsible for all aspects of the study, including conceptualization, methodology, formal analysis, data curation, and writing.

## Data availability statement

The data analyzed in this study are publicly available from the DHS program (https://dhsprogram.com/data). The author did not have special access privileges and is not permitted to redistribute the datasets under the DHS program’s terms of use.

